# Suicidal Ideation Decreases Following Deep Brain Stimulation Across Treatment-Resistant Psychiatric Disorders

**DOI:** 10.64898/2026.12.22.26371199

**Authors:** Kyle Tsai, Eric R. Cole, Nisha Giridharan, Victoria Gates, Grace Leslie T. Nitcheu, Michelle Avendano-Ortega, Kalman A. Katlowitz, Saipravallika Chamarthi, Rick R. Hanish, Vinayak Belavadi, Zachary Perry, Eric A. Storch, Nidal Moukaddam, Sanjay J. Mathew, Nader Pouratian, Wayne K. Goodman, Sameer A. Sheth, Nicole R. Provenza

## Abstract

**Introduction:** Treatment-resistant psychiatric disorders significantly increase suicide risk. Deep brain stimulation (DBS) for these disorders can improve primary symptoms, but its effect on suicidal ideation is not well studied.

**Objective:** To characterize longitudinal changes in suicidal ideation following DBS for psychiatric disorders.

**Method:** We retrospectively analyzed longitudinal Columbia-Suicide Severity Rating Scale (C-SSRS) assessments from 20 patients who received DBS across three clinical trials: 10 with obsessive-compulsive disorder (OCD), 8 with unipolar depression, and 2 with bipolar depression. To quantify suicidal ideation, we analyzed C-SSRS assessments collected at baseline and follow-up visits. We evaluated changes in C-SSRS suicidal ideation intensity scores following DBS activation using linear mixed-effects models.

**Results:** Seventeen of 20 patients reported suicidal ideation at baseline. Group level mean C-SSRS suicidal ideation intensity sub-scores across the full cohort decreased from 8.59 ± 6.09 before DBS to 4.50 ± 6.32 during the first 6 months following activation and decreased further to 1.92 ± 3.87 beyond 6 months. Across the full cohort, suicidal ideation intensity was significantly lower within 6 months of DBS activation (estimated decrease: 3.3 points; 95% CI [1.9, 4.6]). Scores decreased further at longer-term follow-up (estimated decrease between 0-6 months and 6+ months: 2.2 points; 95% CI [1.3, 3.1]). Reductions were also observed across OCD and depression (unipolar and bipolar) subgroups.

**Conclusions:** Suicidal ideation decreased longitudinally following DBS in patients with treatment-resistant OCD, unipolar depression, and bipolar depression. These findings identify reductions in suicidal ideation as a potentially important clinical outcome of psychiatric DBS that warrant prospective investigation.

## INTRODUCTION

Suicide is the tenth leading cause of death in the United States (1), and suicidal ideation is significantly elevated in patients with psychiatric disorders. Nearly 50% of patients with obsessive-compulsive disorder (OCD) (2) or major depressive disorder (3) and roughly 60% of patients with bipolar depression experience suicidal ideation (4) within their lifetime.

Conventional therapies are effective for a large portion of the population, but many patients are considered treatment-resistant as they do not respond to first-line interventions. Deep brain stimulation (DBS) is an established treatment option for selected patients with severe, treatment-resistant OCD, with FDA approval under a Humanitarian Device Exemption (5). DBS has also demonstrated promising therapeutic effects in open-label clinical studies of treatment-resistant unipolar and bipolar depression (6,7).

Although psychiatric DBS trials have focused on disorder-specific outcomes, suicidal ideation is an important secondary clinical outcome that may change during treatment. Prior studies have reported suicide attempts and suicidal ideation following psychiatric DBS, citing concerns for patient safety(8,9). However, it remains incompletely understood whether similar changes in suicidal ideation are observed across different psychiatric indications and how these changes evolve longitudinally following DBS.

Here, we retrospectively analyzed longitudinal suicidal ideation assessments from 20 patients undergoing DBS across three clinical trials for treatment-resistant OCD, treatment-resistant unipolar depression (TRD), and treatment-resistant bipolar depression (TRBD). We sought to characterize changes in suicidal ideation following DBS activation and determine whether similar patterns were observed across diagnostic indications.

## METHODS

### Participants

We retrospectively analyzed records of 20 patients receiving ventral capsule (VC) DBS as part of 3 clinical trials at Baylor College of Medicine (N = 18) and University of Texas Southwestern Medical Center (N = 2) from December 2019 to June 2026. The OCD (N = 10) and TRD (N = 8) trials are completed, while the TRBD (N = 2) trial is ongoing. Trials were approved by the FDA and institutional review boards. Relevant trial information is summarized in Table 1.

**Table 1:** Clinical Trial Inclusion and Exclusion Criteria. Summary of inclusion and exclusion criteria for the patients selected for each clinical trial. The clinical scales used were the Yale-Brown Obsessive-Compulsive Scale (Y-BOCS), Hamilton Depression Rating Scale (HDRS), Montgomery-Åsberg Depression Rating Scale (MADRS), Columbia-Suicide Severity Rating Scale (C-SSRS), and the Clinical Global Impressions–Severity (CGI-S). (a) Previous SSRIs that OCD patients did not respond to include fluoxetine, fluvoxamine, citalopram, escitalopram, sertraline, and paroxetine. (b) Treatment categories for TRD patients included SSRIs, SNRIs, TCAs, other antidepressants, lithium-addition, irreversible MAOIs, antidepressant augmentation with an atypical antipsychotic medication. (c) FDA-approved medications for TRBD patients include olanzapine/fluoxetine, quetiapine, lurasidone, cariprazine, and lumateperone.

|  | OCD | TRD | TRBD |
|---|---|---|---|
| Trial Approval Information | NCT04281134, UH3NS100549, IDE G170268, H-40255, H-44941, H-49155 | NCT03437928, UH3NS103549, G180300, H-43036 | NCT06599099, UH3NS136631, G240035, H-53761 |
| Age | 21-70 | 22-70 | 22-64 |
| Diagnostic Inclusion Criteria | At least a five-year history of treatment-refractory OCD that causes substantial subjective distress and impairment in functioning | DSM-5 diagnosis of major depressive disorder. A current major depressive episode ≥ 24 months duration and/or recurrent illness with at least a total of 2 lifetime episodes (including current episode >12 months) | Bipolar I disorder confirmed by SCID-5, currently in a major depressive episode |
| Severity Inclusion Criteria | Y-BOCS ≥ 28 | HDRS ≥ 20 and MADRS ≥ 27 | MADRS ≥ 27, CGI-S > 4, and YMRS < 12 |
| Treatment-Resistance Inclusion Criteria | Failed to respond to ≥ 3 SSRIs (a), clomipramine, and augmentation of an antipsychotic<br>Previous trial of Cognitive Behavioral Therapy (25 hours of Exposure and Response Therapy) | Failure to respond to a ≥ 4 treatments from ≥ 2 categories (b)<br>Previous trial of Electroconvulsive Therapy (ECT) (lifetime) | Failure to respond to ≥ 4 interventions, including ≥ 2 FDA-approved medications (c) or ECT |
| Condition Exclusions | Any lifetime diagnosis of psychotic disorders<br>Substance abuse within 6 months | Any lifetime history of psychotic or seizure disorder<br>Bipolar disorder with rapid cycling<br>Clinically significant Cluster A or B personality disorder<br>Substance abuse within 6 months | Any lifetime history of a psychotic disorder<br>Meets criteria for a manic or hypomanic episode or rapid cycling<br>Clinically significant personality disorder<br>Substance use disorder within 12 months |
| Suicide-Risk Exclusions | Deemed at high risk of suicidal behavior or impulsivity, per clinical opinion assessments | Current substantial suicidal risk: plan or clear immediate intent for self-harm, or made a suicide attempt within the last year, or as identified on the C-SSRS | Patient at serious and imminent risk of suicide and not suitable for an outpatient study, in the judgement of the investigators |

### Surgical Procedure

We identified target trajectories using preoperative MRI and placed DBS leads using robotic stereotaxy as previously described (10). All patients were implanted bilaterally with leads targeting the ventral portion of the internal capsule, placed either anterior to the anterior commissure, targeting the ventral capsule/ventral striatum (VC/VS), or posterior, targeting the ventral capsule/bed nucleus of the stria terminalis (VC/BNST). We additionally implanted TRD patients with DBS leads in the subcallosal cingulate (SCC) as part of the dual-target trial design. We implanted OCD patients (11) with the Medtronic 3387 leads, TRD patients (12) with Boston Scientific Cartesia directional leads, and TRBD patients with Medtronic SenSight B33015 leads.

### Clinical Scales and Descriptive Statistics

We assessed suicidal ideation using the Columbia-Suicide Severity Rating Scale (C-SSRS), administered at 1-3 pre-DBS baseline visits and at monthly or biweekly post-DBS follow-up visits for approximately 12 months as part of the clinical trials (number of scales collected: OCD: 24.0 ± 2.0; TRD: 17.8 ± 5.8; TRBD: 12.5 ± 2.1). We quantified suicidal ideation using the C-SSRS intensity sub-score (0-25), with higher scores reflecting worse suicidal ideation. For each patient, we calculated their mean C-SSRS intensity sub-score from their baseline assessments to better utilize the limited number of observations. For visits 0-6 months and 6+ months post-DBS activation, we extracted patients’ median sub-score to reduce outlier effects given the larger number of observations. We then calculated the group-level means of each time bin by averaging patient-level summary scores.

We calculated the proportion of patients reporting suicidal ideation at baseline and summarized baseline depressive symptom severity using the Hamilton Depression Rating Scale (HDRS) in the OCD cohort and the Montgomery-Åsberg Depression Rating Scale (MADRS) in the TRD and TRBD cohorts.

### Statistical Analysis

We fit two separate linear mixed-effects models, both with patient-specific random intercepts. Our first model included a DBS status indicator as a fixed effect and compared C-SSRS scores from baseline, 0-6 months, and 6+ months of DBS activation pairwise. The other included days since DBS activation as a fixed effect. We fit these models separately for the full cohort and the OCD and depression (TRD and TRBD) subgroups to assess differences in suicidal ideation across time bins and how it changed longitudinally following DBS. Fixed-effect significance was assessed using two-sided Wald tests with a 95% confidence interval and a significance level of 0.05.

## RESULTS

### Descriptive Results

Seventeen of the 20 patients (8/10 OCD, 2/2 TRBD, and 7/8 TRD) had non-zero pre-surgical baseline suicidal ideation. The cohort level mean C-SSRS intensity sub-score was 8.59 ± 6.09 at baseline, dropped to 4.50 ± 6.32 during the first 6 months of DBS, and decreased further to 1.92 ± 3.87 beyond 6 months. Baseline depressive symptom severity was elevated across diagnostic groups, with mean HDRS scores of 24.2 ± 5.5 in OCD and MADRS scores of 38.0 ± 5.7 and 36.4 ± 4.8 in TRBD and TRD, respectively.

Based on changes in C-SSRS intensity scores across the 3 assessment periods, we categorized individual trajectories as decreasing, variable, or worsening. Of the 17 patients with elevated baseline suicidal ideation, 12 (5 OCD, 5 TRD, 2 TRBD) showed a sustained decrease in suicidal ideation over time, 3 (2 OCD, 1 TRD) showed variable trajectories, and 2 (1 OCD, 1 TRD) showed worsening trajectories. Patient-level data are reported in Supplementary Figure 1.

### Statistical Analysis Results

For the full cohort, our mixed effects model estimated a 3.3 point (95% CI [1.9, 4.6], p = 5.0 × 10^−6^) decrease in C-SSRS intensity from baseline to 0-6 months after DBS activation (Figure 1). This further decreased by 2.2 (CI [1.3, 3.1], p = 3.8 × 10^−6^) between 0-6 months and 6+ months of DBS. For OCD patients, this decrease was 2.4 (CI [0.54, 4.3], p = 0.012) and 1.5 (CI [0.34, 2.7], p = 0.012), respectively, while the decrease for depression patients was 4.2 (CI [2.2, 6.3], p = 5.4 × 10^−5^) and 3.4 (CI [1.8, 4.9], p = 2.1 × 10^−5^). This decrease was larger when comparing scores from baseline to 6+ months of DBS (full cohort CI: [3.8, 6.6], p = 6.1 × 10^−13^; OCD CI: [2.2, 5.5], p = 3.6 × 10^−6^; depression CI: [5.1, 10.3], p = 5.7 × 10^−9^).

**Figure 1:**
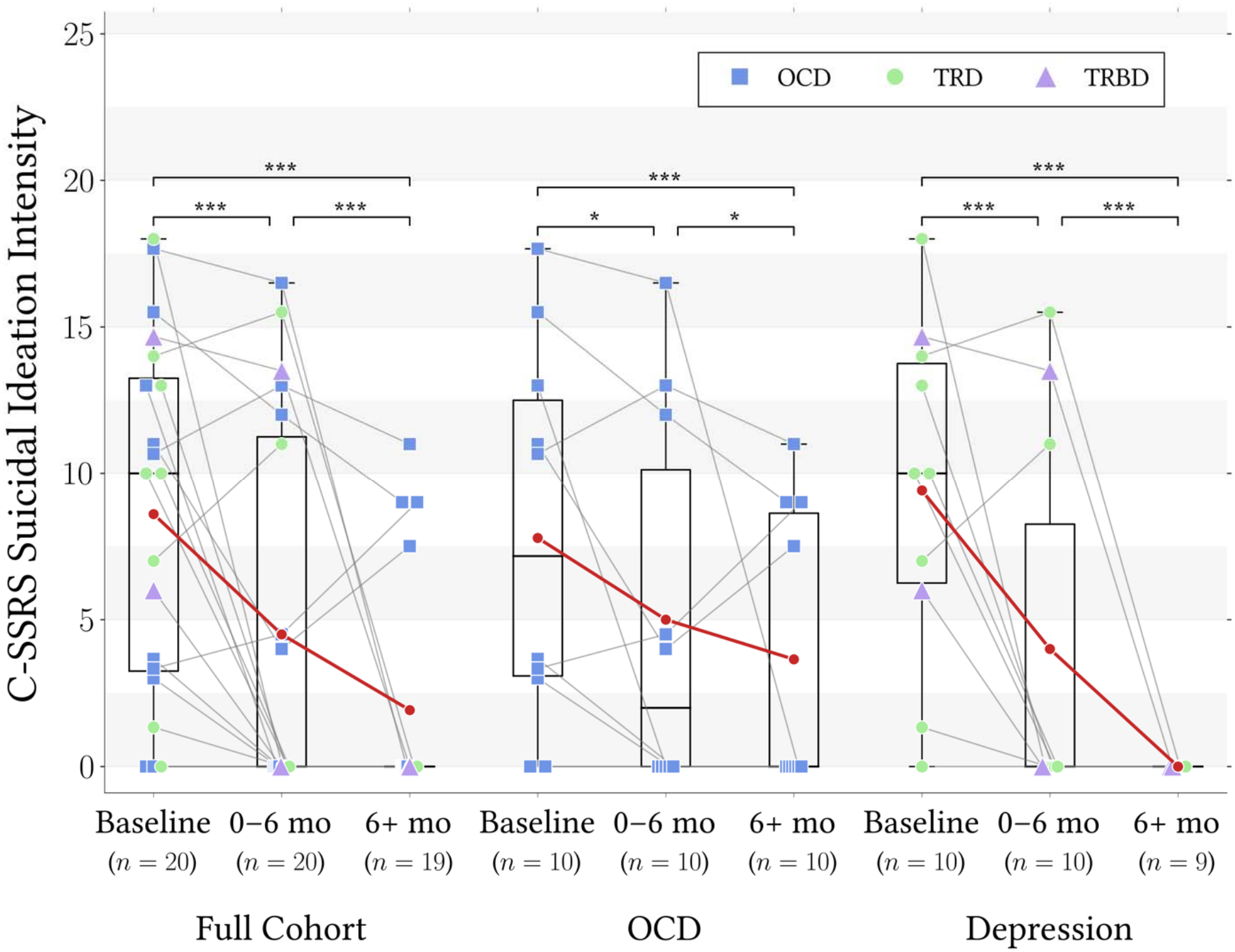
C-SSRS suicidal ideation intensity sub-scores before and after DBS activation. Each point in the baseline bin represents the mean C-SSRS from the baseline visits. Each point in the 0-6 month and 6+ month time range represents the median C-SSRS across visits within the given time range for one patient (see Descriptive Statistics section). The blue squares represent OCD patients, the green circles represent TRD patients, and the purple triangles represent the TRBD patients. The boxplots summarize the descriptive changes in C-SSRS suicidal ideation intensity for the full cohort as well as the OCD and depression subgroups. One star indicates p < 0.05, and three stars indicate p < 0.001, as calculated from our linear mixed effects models.

Furthermore, these decreases occurred longitudinally with DBS. In the full cohort, suicidal ideation decreased by 0.69 per 100 days (95% CI 0.43 to 0.95; p = 2.2 × 10□□). Suicidal ideation decreased by 0.37 per 100 days for OCD (95% CI 0.09 to 0.66; p = 0.011) and 1.95 for depression (95% CI 1.4 to 2.5; p = 1.7 × 10^−12^).

## DISCUSSION

In our retrospective analysis of 20 patients undergoing DBS for treatment-resistant psychiatric disorders, 85% reported baseline suicidal ideation. Though one patient experienced an increase in suicidal ideation intensity and prematurely exited the study, cohort-level scores decreased following DBS activation, with reductions observed within the first six months and lower scores at longer-term follow-up. These improvements in suicidal ideation may represent an important transdiagnostic clinical outcome of psychiatric DBS.

Although patients differed in their primary diagnoses and stimulation targets, all received stimulation of the VC. Previous studies have implicated VC circuitry in affective regulation, reward processing, and cognitive control (13,14), raising the possibility that modulation of these circuits contributes to changes in suicidal ideation. However, reductions in suicidal ideation may also reflect improvements in underlying psychiatric symptoms rather than a distinct effect of stimulation on suicidality. Because DBS is a surgical option pursued after multiple unsuccessful treatments, lack of improvement in primary symptoms may worsen suicidality by reinforcing the feeling of hopelessness, a possible explanation for one of our patients who experienced worsening C-SSRS scores. Further investigation of the relationship between longitudinal changes in suicidal ideation and primary psychiatric symptom severity may help clarify these possibilities.

These findings highlight the importance of assessing suicidal ideation as a distinct clinical outcome in psychiatric DBS studies. Although these studies have traditionally focused on disorder-specific symptom improvement, changes in suicidal ideation may represent an additional clinically meaningful dimension of treatment response. Prospective studies incorporating standardized longitudinal assessments of suicidal ideation alongside primary psychiatric outcomes will be important for determining the consistency, durability, and clinical significance of these observations. Emerging behavioral tasks that probe implicit associations with death (15) should be integrated in future studies to complement the C-SSRS by providing an objective measure of suicidality.

While promising, these findings should be interpreted under several limitations. First, patients with a high risk of suicide were excluded from trial eligibility, limiting the generalizability of our results. Second, the TRBD trial only had two patients at the time of analysis; further studies in a larger cohort are required to distinguish group-level effects from TRD. Third, because the TRD patients also received concurrent SCC stimulation, their reduction in suicidal ideation cannot solely be attributed to VC stimulation. Lastly, because these patients were enrolled in a high-touch trials, it is not entirely possible to separate the DBS and social effects.

## CONCLUSION

In our cohort of 20 patients with treatment-resistant psychiatric disorders, suicidal ideation decreased following DBS. These findings identify suicidal ideation as a potentially important transdiagnostic outcome of psychiatric DBS and motivate prospective studies to characterize its relationship with primary psychiatric symptom improvement.

## Data Availability

All data produced in the present study are available upon reasonable request to the authors.

## ACKNOWLEDGEMENTS

We are grateful to the patients and their families for their involvement in the research program. This research included participants from clinical trials NCT03437928, NCT04281134, and NCT06599099. Activa PC+S and Summit RC + S devices were donated by Medtronic as part of the BRAIN Initiative Public-Private Partnership Program. This work was supported by the NIH NINDS BRAIN Initiative via contracts UH3NS100549 (W.K.G., S.A.S., N.R.P.), UH3NS103549 (S.A.S., N.P., W.K.G.), and UH3NS136631 (W.K.G., S.A.S., N.R.P.), R01MH139889 (N.R.P.), the McNair Foundation (S.A.S., N.R.P.), and the Gordon and Mary Cain Pediatric Neurology Research Foundation (S.A.S.).

---

**Supplementary Table 1:**
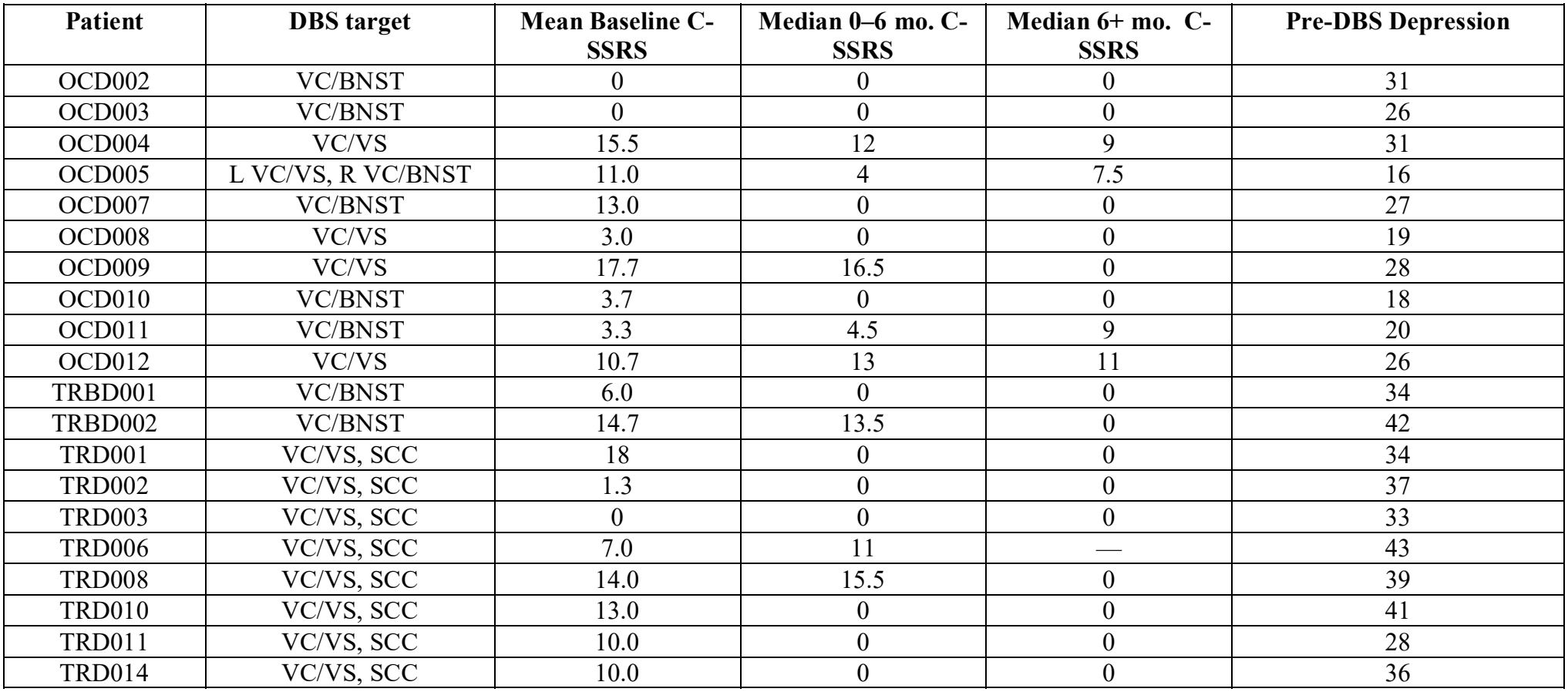
Implant location, mean or median C-SSRS suicidal ideation intensity scores at each time point (baseline, 0-6 months after DBS, 6+ months of DBS), and baseline depression scores for each patient. C-SSRS scores are on a scale of 0-25. Depression scores were measured using the HDRS for OCD (0-52; 19+ represents severe depression) and the MADRS for TRBD and TRD (0-60; 35+ represents severe depression).

**Supplementary Figure 1:**
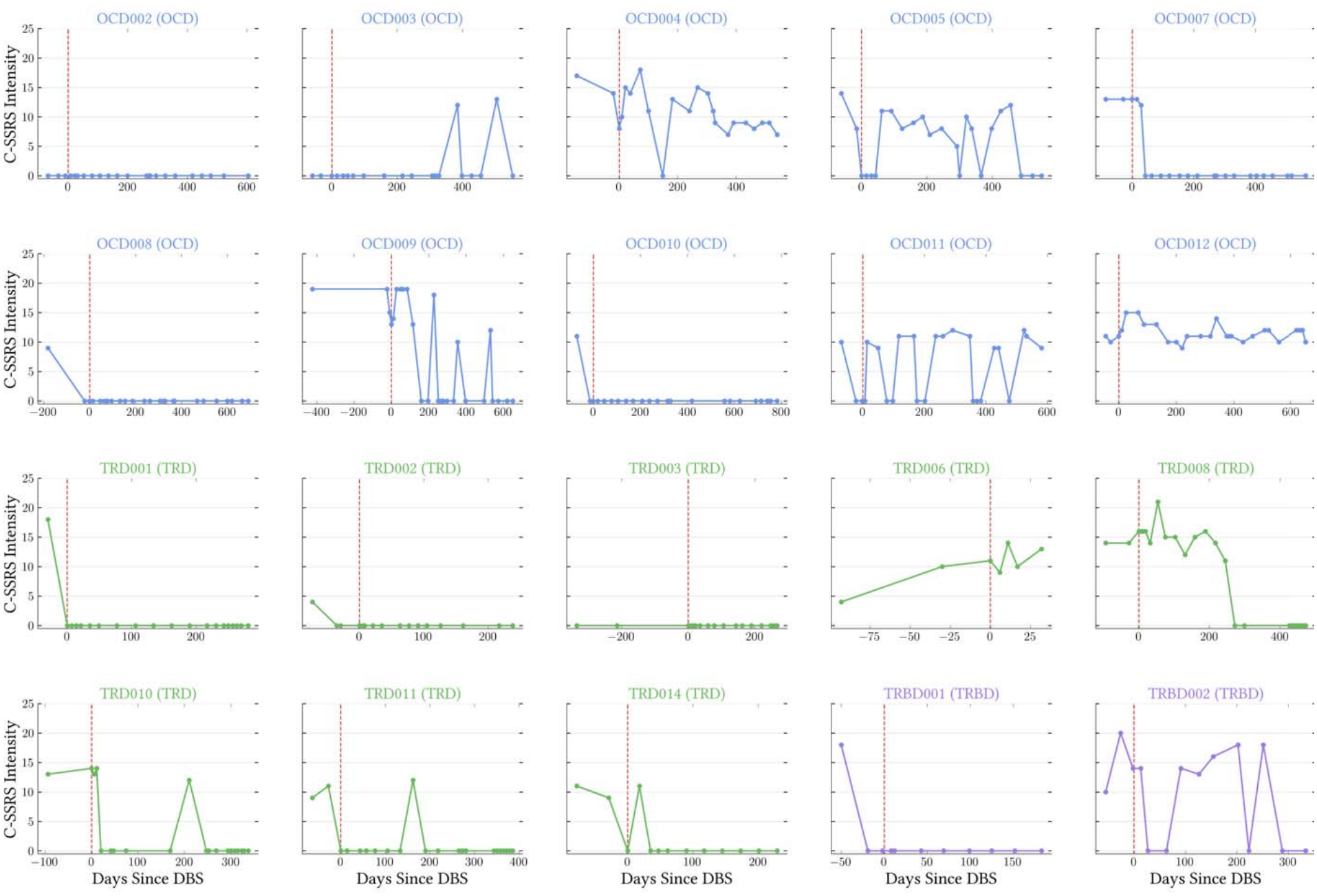
Individual longitudinal C-SSRS data for each of the 20 patients in our cohort. A red dotted line is shown to denote the first day of DBS.

